# Sleep staging from smartphone audio: the Sleep Cycle algorithm against at-home polysomnography in a community and clinical sample

**DOI:** 10.64898/2026.12.17.26370749

**Authors:** Maria Larsson, Mikael von Holst, Meg Pillion, Emilio Jorge, Pureum Kim, Emil Carlsson, Mason Vozzo, Michael Gradisar, Mikael Kågebäck

## Abstract

**Aims:** To evaluate the performance of a smartphone audio-based sleep-staging algorithm against polysomnography (PSG) at home.

**Focus technology:** Sleep Cycle sleep-staging algorithm (Sleep Cycle AB), applied offline to smartphone audio.

**Reference technology:** Ambulatory PSG, scored to AASM v2.5 criteria in 30-second epochs.

**Sample:** 247 adults (127 female, aged 22–69 years), 32% with moderate-to-severe sleep apnea, each sleeping alone.

**Design:** One night of simultaneous PSG and smartphone audio recording at home on a study-issued iPhone.

**Core analytics:** Six-fold participant-disjoint internal cross-validation. Agreement summarised as mean per-night Cohen’s *κ* with night-level bootstrap confidence intervals, with sensitivity and specificity for each stage, and Bland–Altman analysis of the three sleep continuity measures.

**Core outcomes:** From audio alone, the algorithm’s four-stage agreement was substantial, *κ* 0.656 [0.641, 0.669], with a macro-averaged F1 of 0.751. Sleep-versus-wake agreement was *κ* 0.712, with sleep sensitivity 0.96 and wake sensitivity 0.78. Mean absolute error was 7.1 minutes for sleep onset latency, 15.3 for wake after sleep onset and 19.6 for total sleep time, with biases under 1 minute and no detectable proportional bias.

**Important additional outcomes:** Agreement showed no detectable variation across apnea severity bands (*κ* 0.652, 0.668, 0.661 and 0.630). Exploratory analysis showed lower agreement in the oldest than the youngest age quartile (*κ* 0.636 versus 0.676).

**Core conclusions:** Smartphone audio alone showed substantial four-stage agreement with PSG, including in participants with moderate-to-severe sleep apnea, under single-sleeper conditions and in the absence of loud interfering environmental sound.

**Registration:** ClinicalTrials.gov NCT07947017

## 1 Introduction

### 1.1 Rationale

While alertness is easily identifiable, defining or pinpointing the transition from wake to sleep onset is not as simple. Sleep experts suggest the transition from wake to sleep is a gradual, dynamic, and complex process that cannot be defined by a single moment or measure (Ogilvie, 2001). This transition process involves the body and brain undergoing a combination of simultaneous behavioural, physiological, EEG, and subjectively reported changes. Currently the gold standard of sleep measurement capturing a multitude of these signals is polysomnography (PSG). However, while PSG might be accurate, it is costly and burdensome. It requires expensive, specialised equipment, and trained technicians to score and set up, making it inaccessible, onerous to participants, and impractical for large scale or long term sleep monitoring. This gap is where consumer sleep devices have emerged as scalable alternatives for convenient, accessible, and longitudinal sleep monitoring.

### 1.2 Background

Wrist-worn devices (i.e., actigraphy) have long been used for sleep assessment since the 1990s (Cole et al., 1992). Ring- and wrist-worn sleep trackers demonstrate moderate to substantial agreement with PSG (Robbins et al., 2024; Schyvens et al., 2025; Svensson et al., 2024). These results have established wearables as a practical benchmark for scalable sleep staging in naturalistic settings without PSG. However, wearables carry some sociodemographic limitations, such as reduced accuracy in darker skin tones for photoplethysmography-based sensing (Colvonen et al., 2020), and the additional cost and accessibility of wearable hardware. Further technological advancements have seen consumer sleep trackers (CSTs) evolve into nearables and airables, which capture contactless signals (Lee et al., 2023).

Airable technology captures respiratory rate and nocturnal movement, known biological signals that change during the transition between wake to sleep (Ogilvie, 2001). These signals can then be analysed by machine-learning algorithms within smartphones. To date, a handful of studies have used audio signal input to measure respiratory rate and/or nocturnal movement to predict sleep staging, showing moderate agreement with PSG (Dafna et al., 2018; Hong et al., 2022; Tran et al., 2023; Xue et al., 2020). However, these studies used laboratory or hospital sleeping environments. One study that added home recordings found that a hospital-trained model fell from 79.8% to 69.2% three-stage accuracy when applied at home, recovering to 76.2% (*κ* 0.557) only after transfer learning and augmentation with home noise (Tran et al., 2023). This highlights the challenges of audio signal staging with competing noise commonly found in the home environment. Yet audio signals are worth pursuing given the considerable benefits such as contactless (e.g., no device related discomfort), ease of accessibility, and low cost since it can use existing hardware (e.g., smartphone).

### 1.3 Significance

Previous research that has investigated sleep staging using audio signals has predominantly been in laboratory environments, with small, homogeneous samples. Given sleep has individual trait-like characteristics like a “fingerprint” (Eggert et al., 2022), research on CSTs needs to be representative of the broader population that uses them. Part of this diversity includes clinical populations. The World Sleep Society identifies sleep-related breathing disorders as an under-evaluated population for CSTs (Chee et al., 2027). Therefore, evaluation in the home environment, on large and diverse samples including those with sleep-disordered breathing is warranted.

### 1.4 Aims

The present study evaluated the performance of a machine-learning sleep-staging algorithm in the home environment using smartphone audio, compared against PSG. We report chance-corrected agreement, stage-specific performance metrics, and sleep continuity measures evaluated in a diverse range of community volunteers and clinical referrals (including people referred for suspected sleep apnea). The algorithm is intended for unsupervised, non-diagnostic consumer sleep tracking. The present study includes exploratory subgroup analyses on whether factors such as age, apnea severity, and co-sleeping influenced model accuracy and are reported without adjustment for multiple comparisons.

## 2 Methods

### 2.1 Sample

Participants were 247 Australian adults (mean age 41.8 years, 51.4% female) recruited via two pathways: 1) clinical referrals for suspected obstructive sleep apnea (OSA), 2) community volunteers, recruited through study advertising and from Sleep Cycle users who had previously consented to research. Volunteers from the user base were selected for little snoring, a proxy for low apnea risk to balance the cohort across apnea severity. Inclusion criteria were: 1) adults aged 22–70 years; 2) willing to sleep alone; 3) willing to abstain from alcohol on the test night; 4) able to understand English. Participants were excluded if they: 1) had a previous diagnosis of OSA or a diagnosis of a chronic movement, cardiac, or respiratory disorder (e.g., Parkinson’s disease or atrial fibrillation); 2) had temporary respiratory symptoms on the test night; 3) were pregnant; 4) self-reported habitual sleep < 5 hours; 5) took medication known to affect the apnea–hypopnea index (AHI). The study was ethically approved and research reviewed by the Bellberry Ltd Human Research Ethics Committee, Adelaide, Australia (approval number 2024-05-693) on September 11 2024. All participants provided written informed consent. Gender was collected at screening as a binary self-report, female or male. Sex assigned at birth was not recorded, so sex and gender cannot be distinguished in these data. The terms male and female are used throughout.

No sample size calculation was performed for this evaluation. The resulting 247 nights gave a 95% confidence interval on the four-stage *κ* of width 0.028. Excluded and analysed participants did not differ detectably in age, body mass index, apnea severity or gender (Supplementary Table S2).

### 2.2 Focus technology

Audio was recorded at 44.1 kHz by research builds 6.25.20 to 6.25.52 of the Sleep Cycle application (Sleep Cycle AB, Gothenburg, Sweden), installed on iPhone 14 (iPhone14,7) handsets (Supplementary Table S3). The algorithm’s architecture predates this study and was already deployed in the application. Using these data the feature set was extended and the loss re-weighted to offset the dominance of light sleep. The resulting configuration was applied offline to the recorded audio, which is why performance was estimated under six-fold participant-disjoint cross-validation rather than from a single-fitted model. The algorithm is deployed in the application as of version 6.26.440. The deployed model shares the architecture and training procedure evaluated here but is fitted on a larger share of the cohort.

Acoustic features were extracted and each 30-second epoch classified as wake, REM, light sleep, or deep sleep. The scored stages were mapped to these four classes as N1 and N2 to light sleep and N3 to deep sleep, with wake and REM unchanged. Participants started the recording and placed the phone nearby (e.g., on the night stand). The audio then passed through the algorithm to produce the sleep report seen in the morning. The same model is also run in real time, scoring each epoch as it ends, from only the audio recorded up to that point. This real-time configuration is used where staging is required before the recording ends.

Feature extraction and the algorithm itself are proprietary. The predictor definitions, their scaling, the model architecture, and its hyperparameters are not disclosed. No participant characteristic enters the model’s input. The model emits a probability over the four stages for each epoch and the reported stage is the highest-probability class. No decision threshold was tuned. Probability calibration was not assessed, and does not bear on the areas under the curve in Figure 2a, which are rank-based. The algorithm applies no artefact detection, epoch rejection, or signal-quality gating. It scores whatever audio it receives, so every epoch retained from the PSG scoring has a predicted stage.

**Figure 1:**
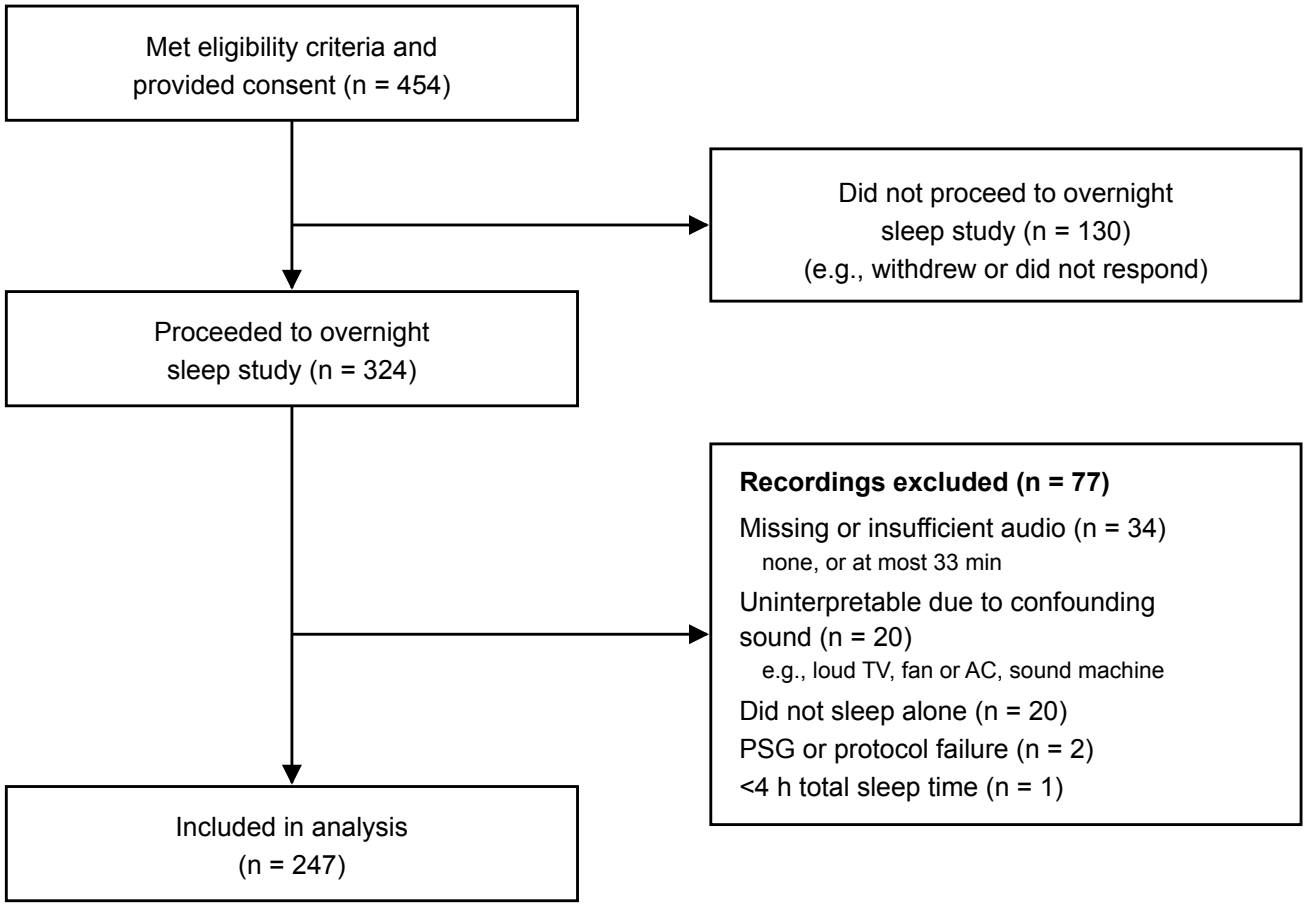
Participant flow through the study. Figure 1 shows participant flow through the study. Of the 247 participants, 153 (62%) were community volunteers and 94 (38%) were clinical referrals. These 247 nights are the study cohort throughout. Participant characteristics are described in Table 1.

**Figure 2:**
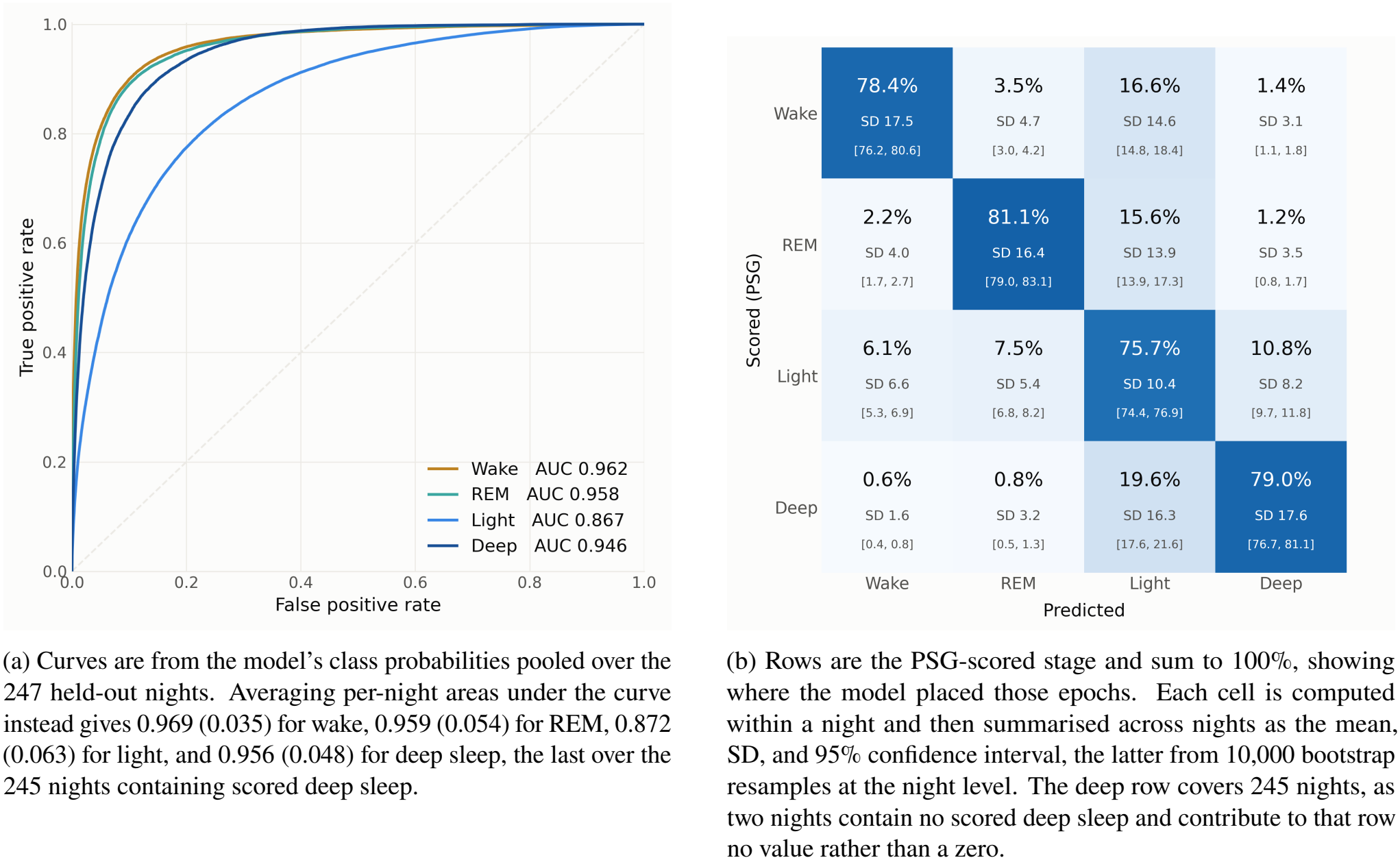
Sleep stage classification performance across the six held-out cross-validation folds (247 nights). (a) Level-specific receiver operating characteristic curves, each stage against all others. (b) Participant-averaged confusion matrix.

The model was pre-trained using two corpora: (1) respiratory-effort signals from four multicentre PSG datasets obtained through the National Sleep Research Resource (Zhang et al., 2018) (SHHS (Quan et al., 1997), MESA (Chen et al., 2015), MNC (Stephansen et al., 2018), and STAGES), and (2) smartphone audio recordings from Sleep Cycle users, each paired with automatically generated sleep-stage labels. Both corpora were collected independently of the present study. Study recordings were made on study-issued handsets under study-created accounts, which cannot be linked to consumer accounts, so overlap with the user-audio corpus could not be verified. Any such overlap would involve different nights on a different phone, not paired with scored PSG. The participant-disjoint partitioning therefore applies to fine-tuning and evaluation, not to pre-training. Characteristics of the pre-training corpora are presented in Supplementary Table S1. The model was fine-tuned using audio recordings and expert-scored PSG labels from the four training folds of the study cohort. No participant in the held-out fold contributed data to fine-tuning.

### 2.3 Reference technology

Type 2 ambulatory PSG (SOMNOtouch RESP; SOMNOmedics GmbH, Randersacker, Germany) was selected for home use. The EEG montage was configured in accordance with AASM guidelines. A qualified sleep technician set up scalp and facial leads and provided instructions for the participant to attach remaining sensors at bedtime at home (e.g., nasal cannula). Signal acquisition rates and filter settings, as exported and as applied at scoring, are given in Supplementary Table S3. Recordings were scored using AASM v2.5 criteria (Berry et al., 2018) by Sleep Testing Australia scorers who received only the PSG, with no access to the smartphone audio or the algorithm’s output. Scoring was divided among 12 scorers. Five accounted for 87% of the recordings and no individual scored more than a third (Supplementary Table S4). Each PSG was accompanied by a data-integrity note stating whether any channel showed artefact and over what period. An artefact on one or more channels was noted on 33 of the 247 analysed nights, most often an EEG, chin EMG, or oximetry signal, and four notes described staging as equivocal in places. Epochs the scorer marked as not scored were excluded. On most nights these occurred before scoring began or after it ended, but on 11 nights they included an interior period (median 10.5 minutes, maximum 64.5; 0.19% of all epochs).

### 2.4 Design, study setting, and procedures

The study used a prospective observational design. Participants underwent a night of PSG and Sleep Cycle application recording at home. The outcome evaluated here was sleep-stage classification against PSG (wake, light, deep and REM sleep). Data collection occurred between 29 May 2025 and 4 March 2026.

Eligibility was assessed through an online questionnaire targeting inclusion and exclusion criteria. Eligible participants provided informed written consent, and were referred to their nearest sleep clinic in South Australia and Queensland for study night booking. Six clinics contributed participants to the analysed cohort.

On the study day, participants attended the sleep clinic, where a qualified sleep technician set up their PSG and provided an iPhone with the application installed. The PSG was programmed to start recording 30 minutes before the participant’s expected sleep time. Lights off was set by the scorer from the time the participant reported to research staff. On 56 of the 247 nights that time preceded the start of the PSG recording, the first recorded epoch was used instead. Audio recordings were excluded where a loud interfering sound, most often a television or fan, was present for the majority of the night. Participants were reminded to sleep alone for the duration of the night and refrain from drinking alcohol that evening. In the evening, participants received an email containing a short instructional video showing how to use the Sleep Cycle application.

The next day participants returned the PSG and iPhone to the sleep clinic, and clinic staff uploaded the data to a secure server. Soon after, participants performed a brief follow-up interview covering study adherence (e.g., slept alone). Participants received AUD$300 and a Sleep Cycle voucher at study completion.

### 2.5 Core analytics and main outcome variables

The study cohort was divided into six participant-disjoint folds. Six models were trained, each on four folds, with one fold held out for testing and another used for checkpoint selection and early stopping. The input set and class weighting were selected using cross-validated results on these same 247 nights. The reported performance is therefore an internal cross-validation of the selected configuration. All results reported combine predictions from the six held-out folds. Agreement was summarised as the mean per-night Cohen’s *κ*, with 95% CIs from 10,000 bootstrap resamples. These capture sampling variation across nights not selection uncertainty. Per-night means are reported throughout. Level-specific precision, sensitivity, specificity, accuracy, and F1 are reported for each stage, together with a participant-averaged confusion matrix and level-specific receiver operating characteristic curves with areas under the curve.

Sleep continuity measures were derived from the scored and estimated hypnograms at 30-second resolution, both taken from the later of lights off and the start of the audio recording, so that each measure spans only the window common to the scoring and the audio. Sleep onset latency is the interval from lights off to the first epoch scored as sleep. Wake after sleep onset is the total wake time between sleep onset and offset. Total sleep time is the total amount of sleep between sleep onset and offset (Berry et al., 2018). These metrics were compared by Bland–Altman analysis, reporting bias, ± 1.96 SD limits of agreement, mean absolute error (MAE), Spearman correlation, and the proportion of nights within 5 and 15 minutes of the scored value. Proportional bias was tested by regressing the difference on the mean of the two methods, and heteroscedasticity by regressing the absolute residuals from that fit on the same quantity. Absolute errors for onset and wake after sleep onset were also summarised across strata of the scored duration.

### 2.6 Additional analytics and exploratory analyses

Six further analyses were conducted. Two followed from the intended use of the technology, two were opportunistic arising from circumstance rather than design, and two were post-hoc. Relating to intended use, agreement was stratified by apnea severity, using AASM-defined AHI bands. The second evaluated the real-time configuration on all 247 nights, as deployed app features depend on staging produced during the night (see Supplementary Table S5). The first opportunistic analysis was on nights on which a bed partner was present, a protocol deviation rather than a planned subgroup. Of the 20 participants who reported not sleeping alone, 18 contributed a usable audio–PSG pair (see Supplementary Table S6). The second was the twenty recordings excluded for interfering environmental sound, because the algorithm applies no signal-quality gating and scores such recordings rather than declining them. The post-hoc analyses were stratified agreement by age in quartiles of the cohort’s own distribution, as shorter sleep of older participants might reduce accuracy (see Supplementary Table S7), and the second was stratified agreement by gender, ethnicity, and recruiting clinic, to address the reporting requirements for fairness and heterogeneity between centres.

## 3 Results

### 3.1 Sleep stage classification

The algorithm achieved a Cohen’s *κ* of 0.656 [0.641, 0.669] against expert-scored PSG across the 247 held-out nights, with a macro-averaged F1 of 0.751 (Table 2). Collapsed to sleep versus wake, agreement was *κ* 0.712 [0.695, 0.729], with sensitivity 0.96 for sleep and 0.78 for wake. Per-stage F1 was similar across the four stages, ranging from 0.710 (deep) to 0.781 (REM). The stages differ in the direction of their errors. Deep sleep was over-called, its precision (0.708) falling below its sensitivity (0.790), while light sleep was under-called, its sensitivity (0.757) falling below its precision (0.786). Wake was the most specifically detected stage (0.961) and REM the most sensitively (0.811).

**Table 1:** Participant and sleep characteristics, 247 nights.

|  |  |
|---|---|
| *Participant characteristics* |  |
| Participants, n | 247 |
| Female, n (%)<sup>a</sup> | 127 (51.4) |
| Age, years, mean (SD) | 41.8 (12.3) |
| Body mass index, kg/m<sup>2</sup>, mean (SD) | 27.8 (6.2) |
| Apnea–hypopnea index, events/h, median [IQR]<sup>d</sup> | 6.7 [3.0–18.0] |
| Recruitment: community / clinical referral, n | 153 / 94 |
| *Apnea severity* |  |
| AHI < 5, n (%) | 98 (39.7) |
| AHI ≥5 to <15, n (%) | 69 (27.9) |
| AHI ≥15 to <30, n (%) | 49 (19.8) |
| AHI ≥30, n (%) | 31 (12.6) |
| *Ethnicity*<sup>b</sup> |  |
| White, n (%) | 170 (68.8) |
| Asian, n (%) | 27 (10.9) |
| Hispanic or Latino, n (%) | 17 (6.9) |
| Black or African American, n (%) | 13 (5.3) |
| More than one category, n (%) | 10 (4.0) |
| Other, n (%) | 9 (3.6) |
| Aboriginal or Torres Strait Islander, n (%) | 1 (0.4) |
| *Polysomnographic sleep characteristics*<sup>c</sup> |  |
| Total sleep time, min, mean (SD) | 411.4 (54.6) |
| Sleep efficiency, %, mean (SD) | 86.8 (8.2) |
| Sleep onset latency, min, median [IQR] | 13.0 [5.5–25.0] |
| Wake after sleep onset, min, median [IQR] | 29.0 [16.5–54.5] |
| REM, % of total sleep time, mean (SD) | 23.5 (6.3) |
| Light (N1+N2), % of total sleep time, mean (SD) | 55.2 (10.7) |
| Deep (N3), % of total sleep time, mean (SD) | 21.4 (9.2) |

<sup>a</sup> Self-reported at screening, as a single item with two response options.
<sup>b</sup> Tick-all-that-apply over six named options and a free-text category; participants selecting more than one are counted once, under *More than one category*.
<sup>c</sup> Derived from the scored hypnogram over the same window the agreement analyses use: from lights off, or from the start of audio recording on the 36% of nights where the application was started after PSG lights off. Sleep efficiency is total sleep time over recorded time from that same origin; the reports carry no lights-on marker.
<sup>d</sup> Hypopneas required a ≥3% desaturation or an arousal (AASM rule 1A).

**Table 2:** Agreement between the algorithm and PSG, 247 nights.

| *Overall agreement* | Cohen's *κ* [95% CI] |  |  |  |  |
|---|---|---|---|---|---|
| Four-stage | 0.656 [0.641, 0.669]; median 0.673 (IQR 0.597–0.732) |  |  |  |  |
| Sleep vs. wake | 0.712 [0.695, 0.729] |  |  |  |  |
| *By stage* | Precision | Sensitivity | Specificity | Accuracy | F1 |
| Wake | 0.767 [0.746, 0.787] | 0.784 [0.762, 0.806] | 0.961 [0.955, 0.966] | 0.934 [0.928, 0.939] | 0.749 [0.733, 0.765] |
| REM | 0.787 [0.767, 0.806] | 0.811 [0.790, 0.830] | 0.948 [0.943, 0.952] | 0.918 [0.912, 0.923] | 0.781 [0.763, 0.798] |
| Light | 0.786 [0.771, 0.800] | 0.757 [0.743, 0.769] | 0.817 [0.804, 0.830] | 0.785 [0.777, 0.793] | 0.761 [0.751, 0.771] |
| Deep<sup>a</sup> | 0.708 [0.679, 0.735] | 0.790 [0.767, 0.811] | 0.932 [0.925, 0.938] | 0.900 [0.894, 0.906] | 0.710 [0.687, 0.732] |
| Macro | 0.762 [0.751, 0.772] | 0.785 [0.775, 0.795] | 0.914 [0.911, 0.918] | — | 0.751 [0.739, 0.761] |

Stage values are the mean of per-night, one-versus-rest values, with a 95% night-level bootstrap interval (10,000 resamples), as are both *κ*. Pooling over epochs instead gives *κ* 0.664 for four stages and *κ* 0.736 for sleep versus wake, with accuracies of 76.8% and 93.3%.
<sup>a</sup> Each deep value uses every night on which it is defined: 247 for specificity, accuracy and F1, 246 for precision (one night on which no deep was called), 245 for sensitivity (two participants with no scored N3). On those two nights the algorithm called deep sleep on 10% and 22% of the night, giving a precision and F1 of zero that are included above.

Separability of each stage from the others is shown in Figure 2a: the area under the curve was 0.962 for wake, 0.958 for REM, and 0.946 for deep sleep, but only 0.867 for light sleep – the least separable stage, and almost half of all epochs. Deep sleep’s lower F1 reflects precision rather than separability.

The confusion matrix (Figure 2b) shows the two dominant error modes. Light and deep sleep were confused in both directions: 10.8% of scored light epochs were called deep and 19.6% of scored deep epochs were called light. The second mode was confusion between light sleep and REM, with 7.5% of scored light epochs called REM and 15.6% of scored REM epochs called light. Averaged over participants, the model’s stage percentages match the scorers’ closely for wake (14.7% vs 14.6%) and REM (20.2% vs 20.0%), and differ modestly for light (45.2% vs 47.0%) and deep sleep (19.9% vs 18.4%).

### 3.2 Performance across subgroups

Across the full range of apnea severity, *κ* was similar across the four AHI categories (Table 3). The severe band sat 0.029 below the rest of the cohort, with a 95% confidence interval spanning zero (−0.084 to +0.023). Treating AHI as a continuous variable showed no detectable trend. The estimated change was −0.008 in *κ* per 10 events per hour (95% CI −0.020 to +0.004).

**Table 3:**
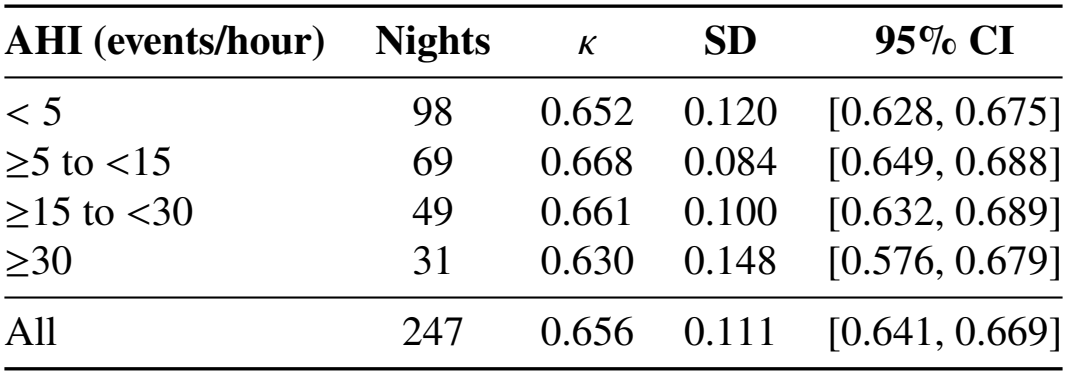
Four-stage agreement by apnea severity. SD is the spread of per-night values; the interval is the precision of the band mean.

| **AHI (events/hour)** | **Nights** | *κ* | **SD** | **95% CI** |
|---|---|---|---|---|
| < 5 | 98 | 0.652 | 0.120 | [0.628, 0.675] |
| ≥5 to <15 | 69 | 0.668 | 0.084 | [0.649, 0.688] |
| ≥15 to <30 | 49 | 0.661 | 0.100 | [0.632, 0.689] |
| ≥30 | 31 | 0.630 | 0.148 | [0.576, 0.679] |
| All | 247 | 0.656 | 0.111 | [0.641, 0.669] |

Agreement also varied modestly with age (Supplementary Table S7): *κ* fell from 0.676 in the youngest quartile to 0.636 in the oldest, and the gradient persisted among participants with an AHI below 15.

Agreement showed no detectable difference by gender, across ethnic groups, between community participants and clinical referrals (despite a mean AHI of 6.7 against 24.1), or between the six recruiting clinics. The smaller ethnic groups were too small to exclude a difference, and clinic and recruitment pathway are confounded by design. Those two comparisons are therefore not independent (Supplementary Table S8).

The twenty recordings excluded for interfering environmental sound reached *κ* 0.483 [0.414, 0.554], against 0.656 for the analysed cohort. On the 18 nights with a bed partner present, four-stage agreement was *κ* 0.524 [0.451, 0.594] (Supplementary Table S6).

### 3.3 Sleep continuity measures

On 64% of nights the phone began recording before lights off, by a median of 10.4 minutes and up to two hours. Restricted to the 158 nights covered from lights off, onset MAE was 7.0 minutes against 7.1 overall.

All three sleep continuity measures showed biases below one minute in magnitude (Table 4). Disagreement was dominated by dispersion: none of the three biases varied systematically with the size of the measurement, though the limits widened for longer onsets and wake times (Supplementary Table S9). Group-level estimates were close to unbiased, but individual-night errors varied considerably. Sleep onset latency was the most precisely estimated measure (MAE 7.1 minutes, 66% of nights within 5 minutes), and total sleep time had the widest limits of agreement. Figure 3 shows the Bland–Altman plots. The real-time configuration reached *κ* 0.622 [0.607, 0.637] and placed sleep onset 3.8 minutes early [−5.8, −2.0], whereas no systematic bias was detected for the whole-night pass (Supplementary Table S5). Agreement on time spent in each stage was weaker: the algorithm assigned 8.3 fewer minutes per night to light sleep and 6.5 more to deep sleep, both intervals excluding zero (Supplementary Table S10).

**Figure 3:**
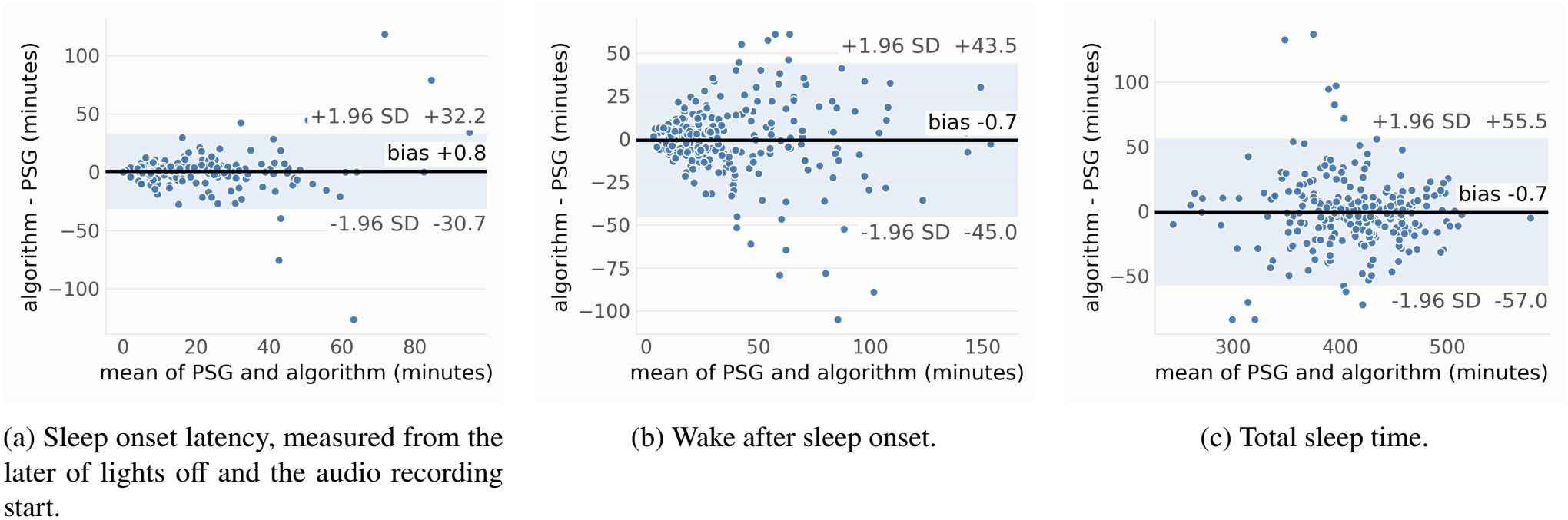
Bland–Altman analysis of the sleep continuity measures over all 247 nights. The shaded band is the ± 1.96 SD limits of agreement and the solid line the mean bias. The vertical scale differs between panels.

**Table 4:** Agreement with PSG on the sleep continuity measures (*N* = 247 nights).

|  | **Sleep onset latency** | **Wake after sleep onset** | **Total sleep time** |
|---|---|---|---|
| MAE (min) | 7.1 [5.5, 9.0] | 15.3 [13.3, 17.5] | 19.6 [17.1, 22.3] |
| Bias (min) | +0.8 [−1.3, +2.8] | −0.7 [−3.6, +2.0] | −0.7 [−4.3, +2.9] |
| LoA lower (min) | −30.7 [−41.7, −19.0] | −45.0 [−53.0, −37.1] | −57.0 [−65.1, −48.5] |
| LoA upper (min) | +32.2 [+20.5, +42.6] | +43.5 [+37.3, +49.5] | +55.5 [+45.1, +66.5] |
| *ρ* | 0.811 [0.735, 0.871] | 0.745 [0.675, 0.803] | 0.850 [0.792, 0.895] |
| ≤5 min (%) | 66.4 [60.3, 72.1] | 27.5 [21.9, 33.2] | 22.7 [17.4, 27.9] |
| ≤15 min (%) | 88.7 [84.6, 92.3] | 66.0 [59.9, 71.7] | 55.1 [49.0, 61.1] |

Bias is algorithm minus PSG; LoA are the ±1.96 SD limits of agreement; *ρ* is the Spearman correlation. The last two rows are the percentage of nights within 5 and 15 minutes of the scored value. Values are followed by 95% confidence intervals from 10,000 bootstrap resamples at the night level.
On the 36% of nights where audio recording began at or after PSG lights off, latency is measured from the start of the audio recording and is a lower bound on latency from lights off.
Latency was zero for both methods on 34 nights, a floor effect that may conceal disagreement before the window. Excluding those ties raises onset mean absolute error from 7.1 to 8.3 minutes and lowers the proportion within 5 minutes from 66.4% to 61.0%.
Tests of proportional bias and of heteroscedasticity are reported in Supplementary Table S9.

## 4 Discussion

Recent research has demonstrated the feasibility of audio-analysed AI to categorise both two-stage sleep–wake detection and up to four-stage sleep architecture classification (Dafna et al., 2018; Kim et al., 2025; Xue et al., 2020; Hong et al., 2022; Tran et al., 2023). The present study adds to this research, with the algorithm achieving substantial chance-corrected agreement with PSG from audio. Additionally, this study was performed in the home environment on a large and diverse sample, including individuals with sleep-disordered breathing. Homes are typically noisier (30–50 dB; Basner and Smith, 2024; Röösli et al., 2019) than sleep laboratories (∼20 dB; Liebich et al., 2022), so these recordings carry the ambient sound of ordinary use.

### 4.1 Main results and implications

#### 4.1.1 Two-stage classification

The performance evaluation of the algorithm’s sleep–wake classification gives a Cohen’s *κ* of 0.71, which is above the 0.52–0.66 reported for contemporary ring- and wrist-worn devices in cohorts screened to exclude sleep disorders (Robbins et al., 2024; Svensson et al., 2024). Sensitivity was higher for sleep than for wake (0.96 vs 0.78). Lying still while awake is acoustically close to light sleep, so motionless wakefulness is the hardest state to detect from audio (Hong et al., 2022). These values are higher than those for wrist actigraphy in healthy adults, with a meta-analysis reporting actigraph-recorded sensitivity and specificity of 0.89 and 0.53, respectively (Conley et al., 2019). Nonetheless, agreement in the present study varied considerably between individuals. The proportion of correctly scored wake had a standard deviation of 18 percentage points across nights. Overall, these findings support audio-based sleep–wake detection as a feasible measurement, which stands alongside most popular CSTs.

#### 4.1.2 Sleep continuity measures

For the sleep continuity measures, all biases were <1 minute. For WASO and TST these biases did not change detectably with the size of the measurement. Previous evaluations have shown proportional bias in actigraphy, some wearables (e.g., Fitbit, Garmin) and nearables (e.g., SleepScore Max) for TST, and in most devices for time awake in bed (Chinoy et al., 2021). Even for CSTs that are relatively accurate and stable, sleep demonstrates ‘fingerprint’-like traits across individuals (Eggert et al., 2022; Tarokh et al., 2010), highlighting that one device does not fit all. This individual variability is also observed in previous studies (Schyvens et al., 2025), yet the variability demonstrated here is smaller than for the Apple Watch, the best performer in a recent multi-device evaluation (Schyvens et al., 2025).

#### 4.1.3 Four-stage classification

For four-stage classification, the algorithm achieved a Cohen’s *κ* of 0.656 against PSG from audio alone, substantial agreement by conventional benchmarks (Landis and Koch, 1977), with balanced F1 scores across sleep stages. The balance matters because light sleep accounts for 47% of scored epochs: a model that over-predicted it could score well overall while failing on the rarer stages. The ROC curve and the confusion matrix demonstrated where the algorithm has the greatest difficulty separating stages, with a trade-off occurring between light sleep and deep sleep. These results are comparable to previously reported performance: *κ* 0.65 for the Oura Ring Gen 3 in healthy adults (Robbins et al., 2024), *κ* 0.63 for Fitbit’s current algorithm (Charton et al., 2026) and *κ* 0.68^1^ for the Apple Watch (Apple Inc., 2025).

Two caveats bear on such comparisons. First, the populations differ. For example, the Oura Ring Gen 3 reached *κ* 0.31 in clinical patients (Herberger et al., 2025). Both Apple and Fitbit report that higher AHI reduces their staging agreement (Apple Inc., 2025; Charton et al., 2026). Our cohort was partly clinical and substantially larger, at *N* = 247, against the *N* = 20 to 166 of previous evaluations (Apple Inc., 2025; Schyvens et al., 2025). Second, the reported figure is not always comparable. A pooled *κ* is not interchangeable with a mean or median per-night value, and we report the mean throughout, which is the more conservative choice. Some studies report accuracy rather than a chance-corrected measure, which misleads because accuracy is dominated by the most frequent sleep stages (Altini and Kinnunen, 2021).

### 4.2 Additional results and implications

Accuracy of CSTs has been linked to shorter total sleep time (Chinoy et al., 2021), though not in the present study’s cohort (Supplementary Table S7), and many evaluations include only young healthy sleepers. Our cohort included 32% (*n* = 80) with moderate-to-severe sleep apnea, with AHIs spanning the full range. No detectable difference in four-stage agreement was observed across the AHI categories. The World Sleep Society identified sleep-related breathing disorders as a population for which device evaluation evidence is limited (Chee et al., 2027). Our results contribute to that evidence for audio-based staging, with preserved substantial agreement across OSA categories. Similarly, a manufacturer evaluation of Fitbit in people with mild, moderate and severe OSA (*N* = 38) reported substantial agreement (Charton et al., 2026). Agreement in the present study was also stable across gender, ethnicity and recruitment pathway, though the smallest ethnic groups cannot rule out a difference (Supplementary Table S8). Agreement was 0.04 lower in the oldest age quartile than the youngest (95% CI 0.003 to 0.077), concentrated in deep-sleep sensitivity (0.797 vs 0.685), which would mean deep-sleep estimates are least reliable in older users, yet this requires confirmation (Supplementary Table S7).

### 4.3 Limitations and future perspectives

Despite the study’s strengths, our findings need to be placed in context. First, participants were instructed to sleep alone. Bed partners introduce a secondary respiratory rate, albeit a quieter signal. Testing our algorithm on a small sample of co-sleepers with a single PSG-smartphone pair reduced the four-stage Cohen’s *κ* from 0.656 to 0.524 (see Supplementary Table S6 and Figure S1). Audio-based algorithms with separate microphones and PSG for both co-sleepers produce kappas for four-stage and two-stage classifications of 0.47 and 0.50 respectively (Kim et al., 2025). Given that approximately half the population sleeps with a bed partner (Drager et al., 2026; YouGov, 2024), co-sleeping merits attention in future work. Second, recordings dominated by loud interfering sound were excluded. In the 20 of 324 recordings where such sound was present, agreement was lower, at *κ* 0.483. The reported agreement therefore applies to recordings without sustained interfering sound. Third, our research requires replication in other populations and by independent research groups in order to provide greater confidence in the algorithm’s performance. Fourth, while the present study investigated performance in participants with OSA, other sleep disorders were not assessed, and agreement has been lower in insomnia for other consumer trackers (Guo et al., 2025; Kang et al., 2017). Finally, all recordings used a single iPhone model, and were scored by a single provider (Supplementary Table S4). Performance across the microphones and platforms in consumer use is uncharacterised, and each participant contributed one night, so night-to-night reliability cannot be separated from between-person differences.

### 4.4 Core conclusion

The present study evaluated the Sleep Cycle app algorithm’s sleep staging from smartphone audio against PSG in the home environment. Under single-sleeper conditions without loud environmental sound, four-stage agreement was *κ* 0.656 and sleep–wake agreement 0.712, in a cohort spanning the full range of apnea severity. This supports the potential for convenient sleep assessment outside the laboratory. Independent evaluation and further assessment under co-sleeping and noisy conditions are needed.

## Data Availability

Individual participant data from the study cohort are not available. Participants consented to the use of their recordings for the present study only, and that consent does not extend to transfer to third parties. The same applies to the smartphone audio used in pre-training, which was collected from application users under a separate research consent.
The four polysomnography corpora used in pre-training (SHHS, MESA, MNC and STAGES) are available to approved researchers through the National Sleep Research Resource (https://sleepdata.org), under that resource's own access terms.
The approved study protocol is available from the authors on reasonable request.

## Acknowledgements

The authors wish to thank the staff at Sleep Testing Australia for their assistance in the collection of the study data, with special thanks to Rohit Philip, and all the sleep technicians and support staff. We also thank Elias Kjellberg Carlson, Johan Orstadius, and Christian Vigmo for their support in the technical and commercial project management during the study data collection.

The Sleep Heart Health Study (SHHS) was supported by National Heart, Lung, and Blood Institute cooperative agreements U01HL53916 (University of California, Davis), U01HL53931 (New York University), U01HL53934 (University of Minnesota), U01HL53937 and U01HL64360 (Johns Hopkins University), U01HL53938 (University of Arizona), U01HL53940 (University of Washington), U01HL53941 (Boston University), and U01HL63463 (Case Western Reserve University).

The Multi-Ethnic Study of Atherosclerosis (MESA) Sleep Ancillary study was funded by NIH-NHLBI Association of Sleep Disorders with Cardiovascular Health Across Ethnic Groups (RO1 HL098433). MESA is supported by NHLBI funded contracts HHSN268201500003I, N01-HC-95159, N01-HC-95160, N01-HC-95161, N01-HC-95162, N01-HC-95163, N01-HC-95164, N01-HC-95165, N01-HC-95166, N01-HC-95167, N01-HC-95168 and N01-HC-95169 from the National Heart, Lung, and Blood Institute, and by cooperative agreements UL1-TR-000040, UL1-TR-001079, and UL1-TR-001420 funded by NCATS.

The Mignot Nature Communications research was mostly supported by a grant from Jazz Pharmaceuticals to E.M. Additional funding came from: NIH grant R01HL62252 (to P.E.P.); Ministry of Science and Technology 2015CB856405 and National Foundation of Science of China 81420108002, 81670087 (to F.H.); H. Lundbeck A/S, Lundbeck Foundation, Technical University of Denmark and Center for Healthy Aging, University of Copenhagen (to P.J. and H.B.D.S). Additional support was provided by the Klarman Family, Otto Mønsted, Stibo, Vera & Carl Johan Michaelsens, Knud Højgaards, Reinholdt W. Jorck and Hustrus and Augustinus Foundations (to A.N.O.).

This research has been conducted using the STAGES - Stanford Technology, Analytics and Genomics in Sleep Resource funded by the Klarman Family Foundation. The investigators of the STAGES study contributed to the design and implementation of the STAGES cohort and provided data, but did not participate in the analysis or writing of this report. The full list of STAGES investigators can be found at the project website.

The National Sleep Research Resource was supported by the U.S. National Institutes of Health, the National Heart Lung and Blood Institute (R24 HL114473, 75N92019R002).

## Declarations

### Ethics

The study was approved by the Bellberry Ltd Human Research Ethics Committee, Adelaide, Australia (approval number 2024-05-693, approval date 11 September 2024). All participants provided written informed consent prior to participation, including consent for publication. The study was registered at ClinicalTrials.gov (NCT07947017) on 18 November 2026, after data collection was complete.

### Data sharing

The four polysomnography corpora used in pre-training (SHHS, MESA, MNC, and STAGES) are available to approved researchers through the National Sleep Research Resource (https://sleepdata.org), under that resource’s own access terms. Individual participant data from the study cohort will not be shared. Participants consented to the use of their recordings for the present study only, and that consent does not extend to transfer to third parties. The approved study protocol is available from the authors on reasonable request. The smartphone audio used in pre-training was collected from Sleep Cycle users under a separate research consent that likewise does not permit transfer. Neither the staging algorithm nor the code used to develop it is released.

### Declaration of generative AI and AI-assisted technologies

During the preparation of this work M.L. used Claude (Anthropic) to draft and revise manuscript text from content and arguments supplied by the authors, to assist in writing the analysis code that produced the reported statistics and figures, and to check the manuscript against reporting guidelines. E.J. used the same tool in the same way for text he contributed and to review the manuscript. M.v.H., M.P., P.K., E.C., M.V., M.G. and M.K. did not use AI tools in drafting or reviewing their contributions. All analyses were specified by the authors and their outputs checked against the underlying data. The authors reviewed and edited the content as needed and take full responsibility for the content of the article.

## Footnotes

1 A median; the median for the present study is 0.673.

