## Supplementary Tables S1-S10 and Figure S1 for "Sleep staging from smartphone audio: the Sleep Cycle algorithm against at-home polysomnography in a community and clinical sample"

#### Training data

Table S1: Pre-training corpora, and the study cohort for comparison. Counts are the nights actually used in pre-training. Demographic characteristics are taken from each corpus's NSRR harmonized dataset and joined to the nights selected; MNC does not distribute participant demographics.

| Corpus | Train | Val | Age (years) | BMI ($kg/m^2$) | AHI (events/h) | Female (%) |
|---|---|---|---|---|---|---|
| *PSG, respiratory-effort signals* | | | | | | |
| SHHS | 5,233 | 1,095 | 62.3 (10.9) | 28.2 (5.1) | 16.9 (14.9) | 55.2 |
| MESA | 981 | 235 | 68.6 (8.9) | 28.7 (5.5) | 22.8 (18.3) | 58.1 |
| MNC | 421 | 76 | — | — | — | — |
| STAGES | 240 | 48 | 44.4 (13.1) | 29.3 (7.0) | — | 56.7 |
| Total | 6,875 | 1,454 | | | | |
| *Smartphone audio* | | | | | | |
| Sleep Cycle users | 23,582 | 5,660 | not recorded | | | |
| *Study cohort (this study), for comparison* | | | | | | |
| This study | 247 | | 41.8 (12.3) | 27.8 (6.2) | 13.3 (15.7) | 51.4 |

Values are mean (SD). AHI is the NSRR harmonized index with hypopnea requiring $\geq$3% desaturation or an arousal (AASM 2015), the definition used in the study cohort. Harmonized records were matched for 100% of SHHS, 84% of MESA, and 88% of STAGES nights; demographics are computed over the matched subset. The smartphone corpus was collected through the application rather than a study intake, so no demographics exist.

#### Excluded recordings

Table S2: Analysed and excluded recordings compared, as a check on whether exclusions were related to participant characteristics. Of the 324 participants who completed an overnight study, 247 contributed a usable PSG–audio pair and 77 were excluded for the reasons given in Figure 1.

| Characteristic | Analysed ($n = 247$) | Excluded ($n = 77$) | $p$ |
|---|---|---|---|
| Age, years | 41.8 (12.3) | 42.6 (11.3) | 0.60 |
| Body mass index, $kg/m^2$ | 27.8 (6.2) | 27.3 (4.9) | 0.51 |
| Apnea–hypopnea index, events/h | 13.3 (15.7) | 12.6 (15.3) | 0.71 |
| Female, % | 51.4 | 50.6 | 1.00 |

Values are mean (SD) unless stated otherwise. Continuous comparisons are Welch's $t$-test, the gender comparison a chi-squared test. The two groups differ by less than one year of age, 0.5 $kg/m^2$, 0.7 events per hour and 0.8 percentage points of gender composition; no comparison approaches conventional significance.

### Reference technology details

Table S3: PSG signal acquisition, and filter settings both as exported and as applied during scoring.

| Signal | Sampling rate | Filter in exported EDF | Scoring filter |
|---|---|---|---|
| EEG | 256 Hz | none | 0.3–35 Hz |
| EOG | 256 Hz | none | 0.3–35 Hz |
| Chin EMG | 256 Hz | high-pass 10 Hz | 10–100 Hz |
| Leg EMG | 256 Hz | high-pass 10 Hz | none |
| ECG | 256 Hz | high-pass 0.3 Hz, 50 Hz notch | none |
| Airflow (nasal pressure) | 256 Hz | low-pass 1 Hz | none |
| Snore (derived from nasal pressure) | 256 Hz | high-pass 20 Hz | none |
| Plethysmogram | 128 Hz | none | none |
| Thoracic and abdominal effort | 32 Hz | 0.1–1 Hz | none |
| Oxygen saturation, pulse rate | 4 Hz | none | none |
| Body position | 1 Hz | none | none |

Signals were recorded on a SOMNOtouch RESP system (SOMNOmedics GmbH, Randersacker, Germany) and downloaded in DOMINO, which applies the filters in the third column at export; the scored recordings were then displayed in Sleepware G3, which applies the fourth. An R&K headbox was used at all sites except Adelaide, which used an AASM headbox configured to the same R&K channel montage.

At scoring, a 50 Hz notch filter was applied to all channels, and ECG artefact removal to the EEG and EOG channels.

An automated check of the PSG time stamps against the smartphone audio, possible on 243 of the 247 nights, put the residual offset within half a 30-second epoch on every night checked (median 1.7 seconds, maximum 10.4). The remaining four nights lacked the required signal.

Recordings were made on one of six iOS releases across two major versions, iOS 18 on 241 nights and iOS 26 on 6.

Table S4: Agreement between the PSG scorers and an external majority reference.

| Scorer | Nights in this study | Assessments | Five-stage W/N1/N2/N3/R | Three-stage W/NR/R | Two-stage W/sleep |
|---|---|---|---|---|---|
| 1 | 81 | 3 | 84.3 (83.1–85.6) | 95.7 (93.0–98.0) | 98.0 (95.5–99.5) |
| 2 | 30 | 2 | 77.8 (77.1–78.6) | 96.2 (95.0–97.5) | 96.5 (95.5–97.5) |
| 3 | 29 | 3 | 79.5 (69.7–85.6) | 92.9 (89.1–97.0) | 95.0 (90.0–98.0) |
| 4 | 10 | 4 | 81.8 (77.6–86.1) | 91.2 (83.1–97.0) | 93.5 (86.6–98.0) |
| 5 | 4 | 4 | 76.8 (71.1–84.6) | 87.3 (84.1–91.5) | 88.8 (86.1–92.5) |
| 6 | 4 | 2 | 89.5 (89.1–90.0) | 97.0 (95.5–98.5) | 98.0 (97.5–98.5) |
| 7 | 1 | 2 | 78.6 (76.6–80.6) | 90.3 (89.6–91.0) | 93.5 (92.5–94.5) |
| All | 159 | 20 | 80.9 (69.7–90.0) | 92.3 (83.1–98.5) | 94.2 (86.1–99.5) |

Seven of the twelve scorers who scored nights in this study took part in a quality-assurance programme during the collection period, contributing 20 assessments in total. Each scored a quality-assurance record that was also scored by approximately 136 trained scorers, and agreement was measured against the stage chosen by the majority.

Values are the mean across a scorer's assessments, with the range in parentheses. Scorers are numbered by the number of nights they scored in this study and are not identified.

The programme does not report a four-stage figure. Pooling the per-assessment discordance matrices (3,819 epochs, 19 of the 20 assessments) and merging N1 and N2 into light sleep, as in this study, gives 86.3% agreement, against 76.8% for the algorithm on the same four stages. For sleep versus wake the two are 94.2% and 93.3%.

These are percentage agreement rather than $\kappa$, and are not comparable with the $\kappa$ reported elsewhere in this paper. Agreement against a majority reference is higher than agreement between two individual scorers, so these values are not a ceiling for scorer-to-scorer agreement. For calibration, the American Academy of Sleep Medicine's own inter-scorer reliability programme reports 82.6% five-stage agreement using the same majority-reference method (Rosenberg RS, Van Hout S. *J Clin Sleep Med.* 2013;9(1):81-87).

The five scorers without assessments scored 88 of the 247 nights (36%); the quality-assurance records are separate studies, not nights from this cohort, and were scored to AASM v2–3 rather than v3.

#### Real-time configuration

Table S5: Performance of the real-time configuration, in which each 30-second epoch is scored as it ends, using only the audio recorded up to that point.

| **Level** | **Prec.** | **Sens.** | **Spec.** | **Acc.** | **F1** |
|---|---|---|---|---|---|
| Sleep vs. wake | 0.952 [0.944, 0.959] | 0.960 [0.956, 0.965] | 0.743 [0.719, 0.767] | 0.925 [0.919, 0.931] | 0.955 [0.950, 0.959] |
| *Four-stage classification* | | | | | |
| Wake | 0.747 [0.727, 0.768] | 0.743 [0.719, 0.767] | 0.960 [0.956, 0.965] | 0.925 [0.919, 0.931] | 0.714 [0.697, 0.730] |
| REM | 0.757 [0.736, 0.777] | 0.785 [0.765, 0.806] | 0.939 [0.933, 0.944] | 0.906 [0.899, 0.912] | 0.754 [0.736, 0.772] |
| Light | 0.768 [0.752, 0.782] | 0.729 [0.716, 0.742] | 0.805 [0.792, 0.818] | 0.766 [0.757, 0.774] | 0.739 [0.728, 0.749] |
| Deep | 0.680 [0.652, 0.707] | 0.804 [0.782, 0.825] | 0.920 [0.912, 0.927] | 0.892 [0.886, 0.898] | 0.699 [0.676, 0.721] |
| Macro avg | 0.738 [0.728, 0.748] | 0.765 [0.755, 0.776] | 0.906 [0.902, 0.910] | — | 0.727 [0.715, 0.738] |
| **Cohen's $\kappa$: 0.622 [0.607, 0.637], against 0.656 [0.641, 0.669] for the whole-night pass** | | | | | |
| *Four-stage agreement by apnea severity ($\kappa$)* | | | | | |
| **AHI (events/hour)** | **$< 5$** | **$\geq 5$ to $< 15$** | **$\geq 15$ to $< 30$** | **$\geq 30$** | **All** |
| Nights | 98 | 69 | 49 | 31 | 247 |
| $\kappa$, real-time | 0.621 | 0.639 | 0.630 | 0.575 | 0.622 |
| 95% CI | [0.596, 0.644] | [0.614, 0.663] | [0.598, 0.662] | [0.522, 0.625] | [0.607, 0.637] |
| *Sleep continuity measures, minutes* | | | | | |
| **Parameter** | **MAE** | **Bias** | **LoA lower** | **LoA upper** | $\rho$ |
| Sleep onset latency | 8.4 [6.9, 10.1] | −3.8 [−5.8, −2.0] | −33.5 [−43.6, −24.5] | +25.9 [+19.1, +33.2] | 0.680 [0.586, 0.761] |
| Wake after sleep onset | 18.6 [16.3, 21.1] | +3.4 [0.0, +6.6] | −48.7 [−58.0, −39.6] | +55.5 [+47.6, +63.0] | 0.672 [0.589, 0.741] |
| Total sleep time | 21.1 [18.3, 24.2] | +2.5 [−1.4, +6.6] | −59.5 [−67.2, −51.3] | +64.5 [+52.5, +76.5] | 0.807 [0.736, 0.863] |
| *Nights within 5 minutes of the scored value (%)* | | | | | |
| | 57.9 [51.8, 64.0] | 21.1 [16.2, 26.3] | 24.3 [19.0, 29.6] | | |

This real-time configuration is used where staging is required before the recording ends. The whole-night pass reported in Table 2 is used otherwise. Same 247 nights, same model and the same six-fold participant-disjoint procedure.

All values are the mean of per-night values with 95% confidence intervals from 10,000 bootstrap resamples at the night level, as in Table 2. As in Table 2, each deep value uses every night on which it is mathematically defined: 247 for specificity, accuracy and F1, 246 for precision, and 245 for sensitivity. Sleep continuity measures are computed over the same window as Table 4, the later of lights off and the start of recording, with both hypnograms truncated identically; bias is algorithm minus PSG, LoA the $\pm 1.96$ SD limits of agreement, and $\rho$ the Spearman correlation.

Unlike the whole-night pass, the real-time pass places sleep onset systematically early: bias −3.8 minutes with a confidence interval excluding zero, against +0.8 minutes for the whole-night pass. Wake after sleep onset and total sleep time are both shifted slightly upward (+3.4 and +2.5 minutes), but neither interval excludes zero.

### Co-sleepers

Table S6: Co-sleeper sub-sample: characteristics and agreement with PSG, compared with the study cohort. Nights on which a bed partner was present were analysed separately from the main analysis.

| | **Co-sleeper** | **Study cohort** |
|---|---|---|
| *Characteristics* | | |
| Participants, *n* | 18 | 247 |
| Gender (M/F), *n* | 9/9 | 120/127 |
| Age (years) | 40.2 (12.4) | 41.8 (12.3) |
| BMI ($kg/m^2$) | 25.9 (3.3) | 27.8 (6.2) |
| AHI (events/h) | 10.2 (9.5) | 13.3 (15.7) |
| $<5$ / 5–15 / 15–30 / $\geq 30$ | 8 / 4 / 5 / 1 | 98 / 69 / 49 / 31 |
| *Four-stage agreement* | | |
| $\kappa$ | 0.524 (0.160) | 0.656 (0.111) |
| median [IQR] | 0.521 [0.452, 0.605] | 0.673 [0.597, 0.732] |
| 95% CI | [0.451, 0.594] | [0.641, 0.669] |
| *Sleep continuity measures, mean absolute error (min)* | | |
| Sleep onset latency | 12.2 [3.7, 26.2] | 7.1 |
| Wake after sleep onset | 18.3 [10.3, 28.0] | 15.3 |
| Total sleep time | 19.4 [11.2, 29.8] | 19.6 |
| *Sleep continuity measures, bias (min)* | | |
| Sleep onset latency | −7.3 [−22.5, +2.4] | +0.8 |
| Wake after sleep onset | +13.2 [+3.4, +24.4] | −0.7 |
| Total sleep time | −8.1 [−21.1, +4.7] | −0.7 |

Characteristics are mean (SD) unless stated otherwise. $\kappa$ is the mean of per-night values, with 95% confidence intervals from 10,000 bootstrap resamples at the night level. Intervals are given for the co-sleeper sub-sample; the study-cohort values are those of Table 4, where their intervals are reported.

Of the three measures only wake after sleep onset has a bias whose interval excludes zero: with a bed partner present the algorithm assigns 13.2 more minutes to wake after sleep onset.

Of the 20 participants who reported not sleeping alone, 18 contributed a usable audio–PSG pair and are analysed here; of the remaining two, one did not start the application and no recording was retrieved for the other.

Bed-partner presence was self-reported at the night level and its duration is unknown; on at least one night the partner was present only for part of the night.

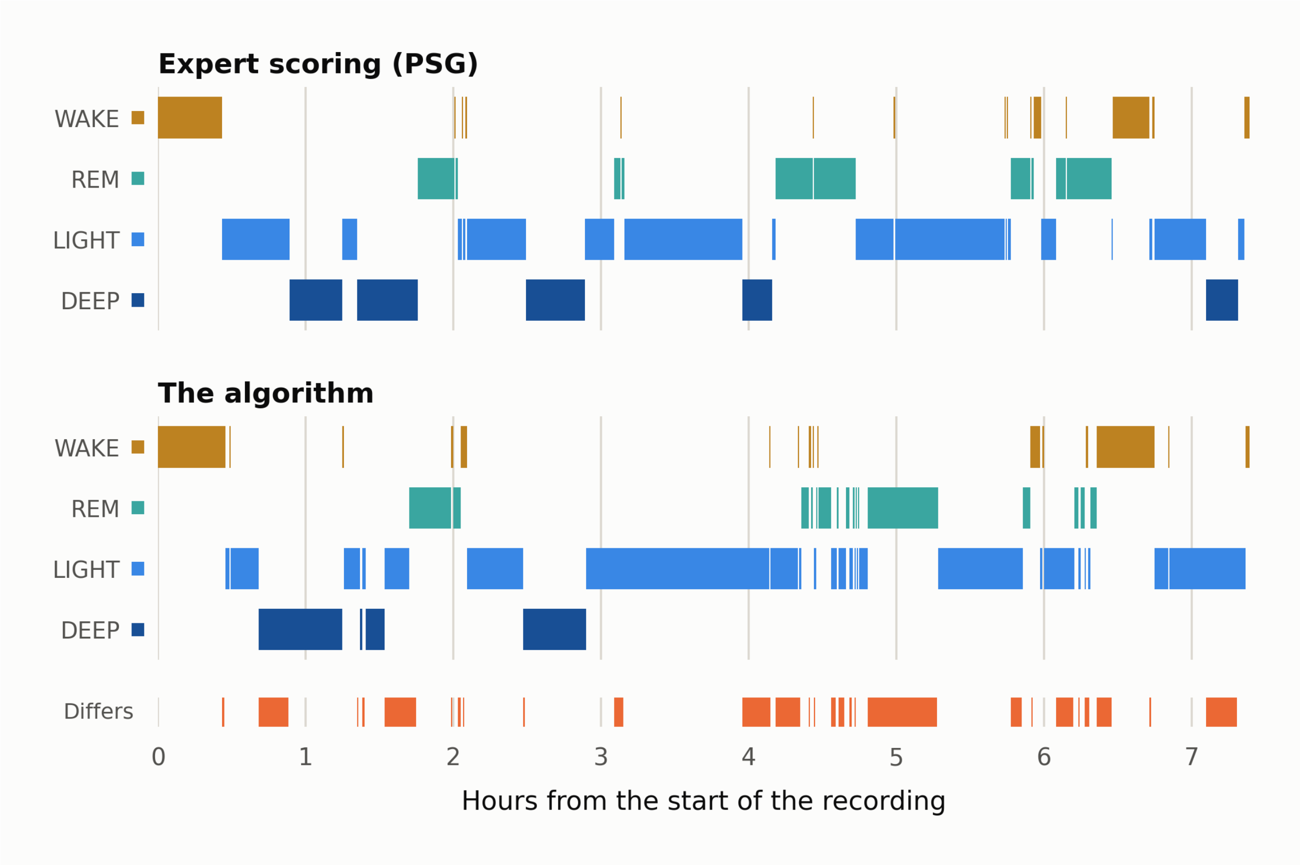


Figure S1: Example night from the co-sleeper sub-sample. Each stage occupies its own lane, with a bar where that stage was scored, in 30-second epochs; the upper block is the PSG scoring and the lower one the algorithm’s. The strip beneath marks the epochs where the two differ. The night shown is the median night by agreement ($\kappa$ 0.511), and 67.8% of its epochs agree. The algorithm confines all of its deep sleep to the first three hours, whereas the scoring distributes it across the whole night to 7.3 hours, and calls a 28-minute block at around five hours REM where the scoring has light sleep and brief wake. It scores 37 minutes of wake after sleep onset against the scorer’s 24, the excess wake reported in Table S6.

### Age

Table S7: Four-stage agreement by age. Bands are quartiles of the cohort's own age distribution rather than conventional brackets, so that each carries a similar number of nights; age has no externally defined cut-offs equivalent to those used for apnea severity in Table 3. Same 247 nights, same model and the same six-fold participant-disjoint procedure.

| **Age (years)** | **Nights** | **Mean age** | **Mean AHI** | **$\kappa$ [95% CI]** | **$\kappa$, real-time [95% CI]** |
| --- | --- | --- | --- | --- | --- |
| 22–31 | 71 | 27.2 | 6.6 | 0.676 [0.652, 0.699] | 0.654 [0.629, 0.677] |
| 32–42 | 58 | 37.8 | 13.7 | 0.653 [0.624, 0.680] | 0.617 [0.585, 0.648] |
| 43–50 | 56 | 46.3 | 15.1 | 0.655 [0.624, 0.687] | 0.615 [0.579, 0.649] |
| 51–69 | 62 | 58.2 | 19.1 | 0.636 [0.608, 0.662] | 0.597 [0.568, 0.625] |
| All | 247 | 41.8 | 13.3 | 0.656 [0.641, 0.669] | 0.622 [0.607, 0.637] |

| **Age (years)** | **Wake** | **REM** | **Light** | **Deep** | **TST (min)** |
| --- | --- | --- | --- | --- | --- |
| 22–31 | 0.816 [0.768, 0.859] | 0.837 [0.805, 0.867] | 0.739 [0.717, 0.762] | 0.797 [0.764, 0.829] | 419.6 (60.5) |
| 32–42 | 0.772 [0.717, 0.822] | 0.789 [0.743, 0.829] | 0.756 [0.726, 0.784] | 0.796 [0.747, 0.837] | 418.6 (46.3) |
| 43–50 | 0.762 [0.691, 0.818] | 0.788 [0.735, 0.835] | 0.758 [0.727, 0.789] | 0.789 [0.749, 0.828] | 405.4 (53.2) |
| 51–69 | 0.763 [0.700, 0.820] | 0.779 [0.737, 0.824] | 0.760 [0.734, 0.786] | 0.685 [0.635, 0.738] | 400.7 (54.4) |
| All | 0.777 [0.747, 0.806] | 0.800 [0.778, 0.821] | 0.753 [0.739, 0.766] | 0.768 [0.746, 0.790] | 411.4 (54.6) |

The upper block is four-stage agreement; the lower block is per-stage sensitivity, pooled over epochs within each band, with total sleep time as mean (SD). Both $\kappa$ are the mean of per-night values; all intervals are 95% bootstrap intervals from 10,000 resamples at the night level, as in Table 2.

Standard deviations of the per-night $\kappa$ are 0.102, 0.111, 0.122 and 0.111 across the four bands (0.111 overall), and 0.102, 0.123, 0.137 and 0.117 for the real-time pass (0.120 overall).

The number of nights in each apnea–hypopnea index band is, from youngest to oldest, 43/20/5/3, 24/17/11/6, 19/15/14/8 and 12/17/19/14 for $< 5$, 5–15, 15–30 and $\geq 30$ events per hour.

Agreement declines across age quartiles, the youngest exceeding the oldest by 0.040 (95% CI 0.003 to 0.077).

Age and apnea severity are correlated in this cohort ($r = +0.331$), though not strongly enough to prevent a two-predictor model separating them (variance inflation factor 1.12). Fitting both, agreement falls by 0.011 per decade of age (95% CI $-0.024$ to $+0.001$) and by 0.005 per 10 events per hour ($-0.018$ to $+0.009$). Taken alone, age is associated with agreement ($-0.014$ per decade, $-0.025$ to $-0.002$), so the adjusted interval is wide and does not resolve the two contributions.

The gradient persists among participants with an apnea–hypopnea index below 15, where the youngest quartile exceeds the oldest by 0.050 (95% CI 0.003 to 0.098), and is not explained by sleep duration: total sleep time is shorter in older participants ($r = -0.162$, $p = 0.01$) but is not associated with agreement ($r = +0.082$, $p = 0.20$).

The decline is concentrated in deep-sleep detection, where sensitivity holds near 0.79 through the first three bands and falls to 0.685 in the oldest, an interval that does not overlap the youngest band's.

#### Gender, ethnicity, recruitment pathway and clinic

Table S8: Four-stage agreement by gender, ethnicity, recruitment pathway, and recruiting clinic. Same 247 nights, same model and the same six-fold participant-disjoint procedure as Table 2.

| **Group** | **Nights** | **$\kappa$ [95% CI]** | **$\kappa$, real-time [95% CI]** | **Age** | **BMI** | **AHI** |
| --- | --- | --- | --- | --- | --- | --- |
| *Gender* | | | | | | |
| Female | 127 | 0.662 [0.642, 0.681] | 0.632 [0.612, 0.651] | 40.8 | 27.4 | 8.1 |
| Male | 120 | 0.649 [0.628, 0.668] | 0.611 [0.588, 0.633] | 42.9 | 28.1 | 18.9 |
| *Ethnicity* | | | | | | |
| White | 170 | 0.660 [0.642, 0.677] | 0.627 [0.608, 0.645] | 43.6 | 28.1 | 15.2 |
| Asian | 27 | 0.649 [0.616, 0.681] | 0.609 [0.564, 0.654] | 36.2 | 24.8 | 10.7 |
| Hispanic or Latino | 17 | 0.695 [0.656, 0.729] | 0.646 [0.595, 0.694] | 37.9 | 26.2 | 6.1 |
| Black or African American | 13 | 0.622 [0.551, 0.687] | 0.597 [0.523, 0.667] | 38.7 | 29.8 | 7.6 |
| Other or multiple | 20 | 0.618 [0.565, 0.663] | 0.593 [0.543, 0.639] | 39.0 | 28.7 | 10.6 |
| *Recruitment pathway* | | | | | | |
| Community volunteers | 153 | 0.658 [0.639, 0.676] | 0.625 [0.605, 0.644] | 38.4 | 26.2 | 6.7 |
| Clinical referrals | 94 | 0.652 [0.629, 0.673] | 0.617 [0.591, 0.641] | 47.3 | 30.3 | 24.1 |
| *Recruiting clinic* | | | | | | |
| Adelaide | 92 | 0.664 [0.640, 0.687] | 0.632 [0.608, 0.656] | 38.2 | 27.0 | 5.5 |
| Chermside | 43 | 0.659 [0.628, 0.688] | 0.626 [0.587, 0.661] | 44.5 | 29.0 | 22.8 |
| Mt Gravatt | 39 | 0.639 [0.609, 0.668] | 0.609 [0.574, 0.642] | 38.1 | 27.7 | 10.0 |
| Bundall | 29 | 0.661 [0.625, 0.696] | 0.615 [0.571, 0.654] | 47.0 | 27.3 | 17.3 |
| Maroochydore | 28 | 0.653 [0.603, 0.698] | 0.621 [0.567, 0.669] | 46.5 | 28.6 | 20.1 |
| Morayfield | 16 | 0.632 [0.562, 0.690] | 0.600 [0.535, 0.656] | 46.8 | 28.4 | 21.9 |
| All | 247 | 0.656 [0.641, 0.669] | 0.622 [0.607, 0.637] | 41.8 | 27.8 | 13.3 |

Age in years, BMI in $kg/m^2$, AHI in events per hour; all are group means. Both $\kappa$ are the mean of per-night values with 95% confidence intervals from 10,000 bootstrap resamples at the night level, as in Table 2. The standard deviation of the per-night $\kappa$ is 0.111 for the cohort and 0.120 for the real-time pass.

Gender was self-reported at screening from two options; sex assigned at birth was not recorded, so sex and gender cannot be distinguished. Male participants carried more than twice the apnea burden of female participants (mean AHI 18.9 against 8.1), and agreement differed by 0.013 (95% CI $-0.014$ to $+0.041$).

Ethnicity was a tick-all-that-apply item over six named options plus free-text “Other”. Categories with fewer than 13 nights are pooled as “Other or multiple”: Aboriginal or Torres Strait Islander ($n = 1$), Other ($n = 9$), and more than one category ($n = 10$). Agreement did not differ across the five categories (one-way ANOVA $p = 0.20$; Kruskal–Wallis $p = 0.14$). The two lowest-scoring groups are also the smallest, so these data show no evidence of a difference rather than evidence of none.

The two recruitment pathways differ substantially in clinical profile: community volunteers had a median AHI of 4.3 with 13.1% moderate-to-severe and were 61.4% female, against 18.5, 63.8%, and 35.1% for clinical referrals. Agreement differed between them by 0.007 (95% CI $-0.022$ to $+0.036$).

Participants attended one of six clinics, one in South Australia and five in Queensland. Clinic and recruitment pathway are confounded by design: the clinics that promoted the study to their incoming patients supplied the referral arm, so the Adelaide site contributed community volunteers only while the referral share at the Queensland sites ranged from 33% to 81%. The two stratifications are therefore not independent tests. Agreement nonetheless showed no detectable heterogeneity across clinics (range 0.632–0.664, SD 0.013; one-way ANOVA $F = 0.44$, $p = 0.82$; Kruskal–Wallis $p = 0.62$).

#### Sleep continuity measures

Table S9: Absolute disagreement between the algorithm and PSG, stratified by PSG-measured duration, over all 247 nights.

| PSG-measured duration (min) | $n$ | MAE (min) | Median AE (min) | 90th pct AE (min) |
|---|---|---|---|---|
| *Sleep onset latency* | | | | |
| 0–5 | 58 | 2.7 | 0.0 | 9.2 |
| >5–15 | 76 | 6.1 | 2.5 | 10.8 |
| >15–30 | 66 | 6.5 | 4.0 | 14.0 |
| >30 | 47 | 15.1 | 6.5 | 29.8 |
| *Wake after sleep onset* | | | | |
| 0–15 | 59 | 8.9 | 6.0 | 21.6 |
| >15–30 | 68 | 10.5 | 7.0 | 19.5 |
| >30–60 | 68 | 16.8 | 14.2 | 32.0 |
| >60 | 52 | 27.2 | 18.8 | 60.3 |

Strata are defined by PSG-measured duration. These are descriptive statistics of the magnitude of disagreement conditional on the reference measurement, not conditional Bland–Altman limits of agreement; signed bias is not reported by stratum because conditioning on one method's measurement induces regression to the mean.

The lowest onset stratum contains the 34 nights on which both methods assigned zero latency after truncation at the common analysis window. These contribute zero error and are why the median absolute error in that stratum is 0.0; they may also conceal disagreement occurring before the window.

Proportional bias is not significant for any measure ($R^2$ 0.007, 0.005 and 0.002; $p$ 0.19, 0.25 and 0.45). The width of the limits does depend on the mean of the two methods, strongly for onset ($R^2$ 0.255) and wake after sleep onset ($R^2$ 0.187) and only weakly for total sleep time ($R^2$ 0.033), all $p < 0.005$. Onset agreement did not differ detectably between the 56 nights where the lights-off mark coincides with the start of the PSG recording and the remaining 191 (mean absolute error 6.7 against 7.2 minutes, overlapping intervals).

Table S10: Agreement on time spent in each sleep stage, over all 247 nights. Computed over the same window as Table 4, with both hypnograms truncated identically. Bias is algorithm minus PSG.

| | PSG (min) | Model (min) | MAE (min) | Bias (min) | $\rho$ | ≤15 min |
|---|---|---|---|---|---|---|
| REM | 97.1 | 98.2 | 20.2 [18.1, 22.4] | +1.1 [−2.3, +4.3] | 0.620 | 52.6% |
| Light | 226.9 | 218.6 | 39.1 [35.2, 43.1] | −8.3 [−14.4, −2.2] | 0.492 | 28.3% |
| Deep | 87.5 | 93.9 | 28.7 [25.8, 31.6] | +6.5 [+1.9, +11.0] | 0.378 | 33.6% |

Means are of per-night values. MAE and bias carry 95% confidence intervals from 10,000 bootstrap resamples at the night level. $\rho$ is the Spearman correlation and the last column the proportion of nights within 15 minutes of the scored duration.

Expressed as a share of total sleep time, the group means agree closely (REM 23.5% against 23.8%, light 55.2% against 53.1%, deep 21.4% against 23.1%), but per-night absolute error is 4.7, 8.9 and 7.0 percentage points respectively.

The algorithm assigns less time to light sleep and more to deep sleep, with intervals excluding zero: the confusion between the two stages reported in Figure 2b accumulates across the night rather than cancelling.
